# Co-production of a UK primary care preconception health intervention: the Co-PREPARE study

**DOI:** 10.64898/2026.12.15.26370523

**Authors:** Lizzy Winstone, Michael P. Daly, Ruth Mears, Jo Williams, China Harrison, Nicola Heslehurst, Marco Bardus, Janine Smith, Nina Pugh, Joe Kai, Majel McGranahan, Danielle Schoenaker, Ruth Kipping

## Abstract

**Background:** Preconception health influences pregnancy outcomes, but provision of preconception care in UK primary care is limited and inequalities in outcomes persist. Acceptable, feasible approaches are needed to integrate preconception support into routine practice.

**Aim:** To co-produce an intervention to improve for the provision of preconception health support in UK primary care.

**Method:** Semi-structured interviews with adults of reproductive age (n=14; 50% women) and primary care professionals (n=15) explored experiences, barriers and intervention preferences. A Nominal Group Technique-informed workshop (eight public participants and ten professionals) prioritised intervention components, informing nine design principles and a provisional intervention specification. Further, separate workshops with public participants (n=7) and professionals (n=11) refined the intervention and supporting materials. Data were analysed iteratively using the Framework Method.

**Results:** Four interview themes highlighted i) inconsistently offered care that is largely dependent on patient initiation; ii) opportunities to introduce preconception support; iii) a need to balance sensitivity, personalisation and feasibility; and iv) requirements for equitable delivery. Workshop participants supported a very brief, optional offer of preconception advice during appropriate routine consultations, supported by clinical system prompts, digital signposting and patient-initiated access to personalised follow-up.

**Conclusion:** Co-PREPARE is a co-produced intervention designed to shift from patient-initiated preconception care towards proactive support embedded within relevant routine contacts. Further refinement with women under 30 and in other UK nations is warranted. Testing the Co-PREPARE intervention in general practice is needed to assess adoption, feasibility, equitable reach and impact.

## How this fits in

Preconception care can improve health before pregnancy, but routine provision in UK primary care remains inconsistent and largely dependent on patients proactively seeking support. Primary care professionals report barriers such as limited consultation time, training and resources. This study co-produced an intervention (Co-PREPARE) with adults of reproductive age and primary care professionals, identifying practical ways to offer preconception support sensitively and proactively during routine consultations. The intervention combines very brief, optional discussions with healthcare professionals in general practice, clinical system prompts and accessible information, with pathways to personalised follow-up as required.

## Introduction

Modifiable preconception risk factors, such as a lack of folic acid, excess weight, smoking and physical inactivity before pregnancy, are associated with adverse pregnancy outcomes, including pre-eclampsia, gestational diabetes, miscarriage, and congenital anomalies (1). These risk factors contribute to maternal and infant morbidity and mortality (2–4), and influence health, developmental, and educational outcomes across childhood (5). In the UK, most women of reproductive age have low levels of physical activity (6, 7), live with overweight or obesity (8), do not take folic acid (9), and one in five smoke before pregnancy recognition (7, 8, 10). The distribution of preconception risk factors is socially patterned, with a disproportionate burden among women living in socioeconomically deprived areas and those from some minoritised ethnic groups (8, 10–14), which may contribute to inequalities in maternal and offspring health (15).

Missed opportunities for preconception counselling, particularly among women with pre-existing medical conditions, have been highlighted in UK confidential enquiries into maternal deaths (16). Survey and qualitative interview findings from diverse women in the UK have highlighted a need for additional preconception support, especially for younger and economically disadvantaged women, as well as high public acceptability of primary care as a setting for this support (17–19). Preconception interventions delivered across healthcare, community and digital settings can improve health knowledge, behaviours and modifiable risk factors, including folic acid use, diet, physical activity and weight (20–22). A systematic review of 22 randomised controlled trials evaluating primary care interventions, identified improvements in preconception risk factors (22), though evidence for improvements in fertility, pregnancy and neonatal outcomes remains limited or inconsistent (20–22). Interventions vary considerably in their content, intensity, target populations and delivery settings (20–22), and none of the primary care trials were conducted in the UK (22). Evidence suggests that paternal preconception health, including smoking, is also associated with pregnancy and offspring outcomes (23–25). Men and partners remain underrepresented in preconception intervention research, even though emerging evidence suggests involving both partners may support health behaviour change (22–26).

Routine NHS preconception care provision for women and partners without chronic health conditions is limited, despite a UK policy focus on prevention (27–29). Improving preconception care is now an explicit Department of Health and Social Care (DHSC) priority, including co-development of care with marginalised communities and embedding preconception health within primary care (30). DHSC has also called for research to develop preconception health interventions involving primary care professionals (PCPs) (30, 31), as primary care is the UK public’s preferred and most common source of reproductive health services (32–34). Primary care offers opportunities to reach women before pregnancy through existing healthcare contacts, for example, a UK study (35) found 85% of women had contact with primary care in the year preceding pregnancy. Although routine consultations, including contraception, medication, and long-term condition reviews, provide potential opportunities to offer preconception support, informed by patients’ medical histories and individual risk factors, systematic approaches to initiating discussions are lacking (29). More socioeconomically advantaged women are more likely to actively seek preconception care (36), raising concerns that reliance on patient-initiated support may contribute to existing perinatal inequalities (37, 38). Increasing demands on primary care and limited consultation time can also make comprehensive preconception care difficult to deliver (39). UK PCPs report gaps in preconception health knowledge, training and resources, uncertainty about professional responsibilities and difficulties coordinating care (40–42). As such, recent systematic reviews have called for inclusive models of preconception primary care with broad reach, co-developed with both healthcare professionals and intended recipients to ensure they are acceptable and relevant, as well as feasible to deliver (40–45).

Recent UK consensus work (involving people of reproductive age and PCPs) identified four priority areas for brief, opportunistic preconception discussions in general practice: preconception knowledge; ideas and expectations; health conditions; and health behaviours (39). A mixed-methods systematic review of 51 studies highlights the importance of sensitive communication, awareness and empowerment, alongside training, resources and clear clinical pathways (46). However, there is limited evidence on how these priorities and preferences can be translated into practical, acceptable, feasible, and equitable approaches to delivering preconception support in routine primary care. The aim of this study was to co-produce (with adults of reproductive age and PCPs) an intervention to support this.

## Method

### Study design

Mixed methods study informed by the MRC framework for developing and evaluating complex interventions (47); stakeholder engagement and co-production were additionally informed by Hawkins’ three-stage framework for co-production and prototyping of public health interventions (48). Figure 1 provides an overview of the intervention development process. This used a sequential mixed methods design combining in-depth interviews with adults of reproductive age and PCPs (November 2025 - June 2026) followed by two rounds of co-production workshops in June and October 2026 (worshops 1, 2a and 2b) with adults of reproductive age and PCPs.

**Figure 1.**
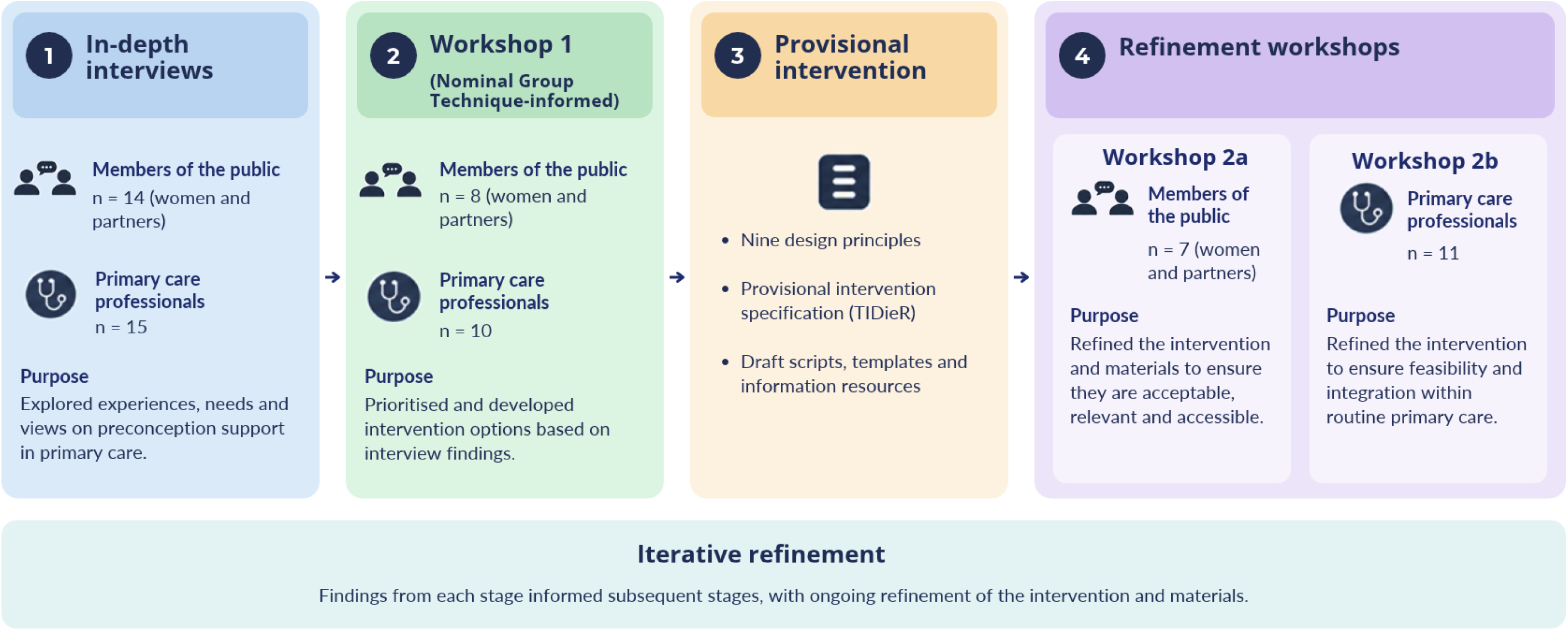
Overview of Co-PREPARE intervention development process.

### Patient and public involvement and engagement

Expert and Public Advisory Groups reviewed the project name, participant information sheets, interview topic guides and suggested additions and refinements to wording, to ensure inclusivity and sensitivity to adults of reproductive age. This advisory contribution supported development of the research materials, alongside the perspectives generated through interviews and co-production workshops with public participants and PCPs.

### In-depth interviews

#### Participants and recruitment

Women of reproductive age and partners of women of reproductive age (‘public participants’) were recruited through community organisations and research engagement networks, including those supporting underserved populations, which advertised the study through their networks in England. Primary care professionals (PCPs) were recruited through NIHR Research Delivery Networks across England. Prospective participants expressed interest through an online form. Public participants were purposively selected to achieve diversity across region of England, index of multiple deprivation, household income, education level, sex, ethnicity, country of birth, sexual orientation, gravidity, and pregnancy desire, while PCPs were selected to represent different professional roles, levels of experience and practice populations. Further recruitment and eligibility details are provided in Supplementary section S1. Participants provided written or recorded verbal consent before interview, according to preference.

#### Data collection

Semi-structured interviews were conducted online with adults of reproductive age and PCPs by MPD (male, PhD, Senior Research Associate with extensive qualitative interviewing experience). Interviews with public participants explored experiences of pregnancy planning, pregnancy and preconception care, preferences for receiving support, and views on accessibility and acceptability. Interviews with PCPs explored their roles and experiences in providing sexual, reproductive and preconception healthcare, opportunities for integrating support into routine consultations, and perceived barriers to implementation. Both groups were invited to comment on preliminary intervention options identified through previous research and existing research (17, 18, 26). Interview topic guides are provided in Supplementary section S2.

#### Analysis

Interviews were audio-recorded and transcribed verbatim. Data were coded using NVivo 7 and analysed by MPD and LW using the Framework Method (49). Following data familiarisation, deductive codes (Supplementary section S3; informed by the study objectives and interview topic guides) were combined with inductive codes developed from the data. Coded data were summarised and compared within a charting matrix, enabling the identification of patterns, similarities and differences across public participant and PCP data. Overarching themes were iteratively developed and refined to support intervention development.

### Co-production workshops

#### Participants and recruitment

Workshop 1 involved both public participants and PCPs. Subsequent refinement workshops separately involved public participants (Workshop 2a) and professionals (Workshop 2b) to allow tailored and detailed discussions. Just under half of the workshop 2a/b participants had taken part in the interviews and/or workshop 1 (Supplementary section S1). Fully informed written consent was provided prior to the workshops.

#### Data collection

Workshop 1 (facilitated by co-production experts) used a Nominal Group Technique-informed approach (50) to discuss and prioritise refined options for intervention content, delivery and implementation, using drag-and-drop ranking. This two-hour online workshop was audio-recorded and transcribed, and used Flinga boards for participants and note-takers (MPD, LW, NP, and RK; LW, NP, and RK are female researchers with extensive experience of qualitative research and public involvement) to record participant reasons for higher or lower ranked options.

A provisional intervention and materials were subsequently reviewed in two online workshops, held separately with public participants (Workshop 2a, facilitated by LW and NP) and PCPs (Workshop 2b, facilitated by LW and RK). These explored acceptability, sensitivity, accessibility, delivery arrangements and feasibility of implementation. Feedback from Workshop 2a informed updated materials considered in Workshop 2b. Workshop 2a and 2b were both audio-recorded and transribed, with additional notes taken by facilitators.

#### Analysis and synthesis

Workshop 1 rankings were considered alongside qualitative discussions and notes rather than treated as consensus. Feedback from the two refinement workshops was synthesised to identify areas of agreement and balance differing priorities. The research team integrated findings across stages to refine the final intervention specification and supporting materials. All data were analysed iteratively, with interview and workshop transcripts revisited and codes, themes and intervention refinements reconsidered and updated multiple times following team discussions at each stage (Figure 1).

Reporting is in accordance with the Consolidated Criteria for Reporting Qualitative Research (COREQ)(51), with additional methodological details available in Supplementary section S1 and the completed checklist provided in Supplementary section S6.

## Results

Participant characteristics are outlined in Table 1. Among public participants, a range of sociodemographic backgrounds, reproductive experiences and pregnancy intentions were represented. Most participants were university educated. Primary care professionals included a range of professional roles and geographical regions.

**Table 1.** Participant characteristics.

| **Public participants** |  |  |  |  |  |  |  |
| **Variable** | **Response categories** | **Interviews** |  | **Workshop 1** |  | **Workshop 2a** |  |
|  |  | **N** | **(%)** | **N** | **(%)** | **N** | **(%)** |
|---|---|---|---|---|---|---|---|
| **Total** |  | 14 | 100.0 | 8 | 100.0 | 7 | 100.0 |
| **Sex** | Female | 7 | 50.0 | 4 | 50.0 | 6 | 85.7 |
|  | Male | 7 | 50.0 | 4 | 50.0 | 1 | 16.7 |
| **Age (years)** | 18-19 | 0 | 0.0 | 0 | 0.0 | 0 | 0.0 |
|  | 20-24 | 0 | 0.0 | 0 | 0.0 | 1 | 16.7 |
|  | 25-29 | 0 | 0.0 | 0 | 0.0 | 0 | 0.0 |
|  | 30-34 | 8 | 57.1 | 4 | 50.0 | 2 | 28.6 |
|  | 35-39 | 2 | 14.3 | 0 | 0.0 | 1 | 16.7 |
|  | 40-44 | 3 | 21.4 | 3 | 37.5 | 3 | 42.9 |
|  | 45-48 | 1 | 7.1 | 1 | 12.5 | 0 | 0.0 |
| **Region of England** | North East | 0 | 0.0 | 0 | 0.0 | 1 | 16.7 |
|  | North West | 1 | 7.1 | 1 | 12.5 | 1 | 16.7 |
|  | Yorkshire and the Humber | 1 | 7.1 | 0 | 0.0 | 0 | 0.0 |
|  | East Midlands | 1 | 7.1 | 1 | 12.5 | 0 | 0.0 |
|  | West Midlands | 4 | 28.6 | 5 | 62.5 | 3 | 42.9 |
|  | East of England | 1 | 7.1 | 0 | 0.0 | 0 | 0.0 |
|  | London | 2 | 14.3 | 0 | 0.0 | 0 | 0.0 |
|  | South East | 1 | 7.1 | 0 | 0.0 | 1 | 16.7 |
|  | South West | 3 | 21.4 | 1 | 12.5 | 1 | 16.7 |
| **Index of Multiple Deprivation quintile\*** | 1 (1-2) | 4 | 28.6 | 2 | 25.0 | 3 | 42.9 |
|  | 2 (3-4) | 2 | 14.3 | 4 | 50.0 | 3 | 42.9 |
|  | 3 (5-6) | 3 | 21.4 | 0 | 0.0 | 0 | 0.0 |
|  | 4 (7-8) | 1 | 7.1 | 0 | 0.0 | 0 | 0.0 |
|  | 5 (9-10) | 4 | 28.6 | 2 | 25.0 | 1 | 16.7 |
| **Household income** | <£13,000-25,999 | 4 | 28.6 | 3 | 37.5 | 1 | 16.7 |
|  | £26,000-47,999 | 0 | 0.0 | 1 | 12.5 | 1 | 16.7 |
|  | £48,000-95,999 | 8 | 57.1 | 3 | 37.5 | 3 | 42.9 |
|  | More than £96,000 | 1 | 7.1 | 1 | 12.5 | 2 | 28.6 |
|  | Not known | 1 | 7.1 | 0 | 0.0 | 0 | 0.0 |
| **Education** | University | 12 | 85.7 | 7 | 87.5 | 7 | 100.0 |
|  | Intermediate | 1 | 7.1 | 1 | 12.5 | 0 | 0.0 |
|  | Secondary school | 0 | 0.0 | 0 | 0.0 | 0 | 0.0 |
|  | Still in education | 1 | 7.1 | 0 | 0.0 | 0 | 0.0 |
| **Ethnicity** | White | 6 | 42.9 | 1 | 12.5 | 1 | 16.7 |
|  | Mixed/Multiple ethnic groups | 0 | 0.0 | 0 | 0.0 | 0 | 0.0 |
|  | Asian/Asian British | 5 | 35.7 | 3 | 37.5 | 3 | 42.9 |
|  | Black/African/Caribbean/Black British | 1 | 7.1 | 1 | 12.5 | 2 | 28.6 |
|  | Other ethnic group | 2 | 14.3 | 3 | 37.5 | 1 | 16.7 |
| **Country of birth** | UK | 6 | 42.9 | 2 | 25.0 | 3 | 42.9 |
|  | Other | 8 | 57.1 | 6 | 75.0 | 4 | 57.1 |
| **Sexual orientation** | Straight / Heterosexual | 11 | 78.6 | 7 | 87.5 | 7 | 100.0 |
|  | Bisexual | 2 | 14.3 | 1 | 12.5 | 0 | 0.0 |
|  | Gay or Lesbian | 1 | 7.1 | 0 | 0.0 | 0 | 0.0 |
|  | Other | 0 | 0.0 | 0 | 0.0 | 0 | 0.0 |
|  | Prefer not to say | 0 | 0.0 | 0 | 0.0 | 0 | 0.0 |
| **Gravidity** | Currently pregnant | 3 | 21.4 | 1 | 12.5 | 1 | 16.7 |
|  | Previously pregnant | 7 | 50.0 | 5 | 62.5 | 3 | 42.9 |
|  | Never pregnant | 4 | 28.6 | 2 | 25.0 | 3 | 42.9 |
| **Pregnancy desire** | Would definitely like (more) children | 9 | 64.3 | 5 | 62.5 | 5 | 71.4 |
|  | Not sure (might like (more) children) | 2 | 14.3 | 0 | 0.0 | 0 | 0.0 |
|  | Would definitely not like (more) children | 2 | 14.3 | 3 | 37.5 | 2 | 28.6 |
|  | Not able to have (more) children | 1 | 7.1 | 0 | 0.0 | 0 | 0.0 |
| **Primary care professional participants** |  |  |  |  |  |  |  |
| **Variable** | **Response categories** | **Interviews** |  | **Workshop 1** |  | **Workshop 2b** |  |
|  |  | **N** | **(%)** | **N** | **(%)** | **N** | **(%)** |
| **Total** |  | 15 | 100.0 | 10 | 100.0 | 11 | 100.0 |
| **Region of England** | North East | 1 | 6.7 | 0 | 0.0 | 1 | 9.1 |
|  | North West | 2 | 13.3 | 2 | 20.0 | 3 | 27.3 |
|  | Yorkshire and the Humber | 2 | 13.3 | 0 | 0.0 | 2 | 18.2 |
|  | East Midlands | 0 | 0.0 | 0 | 0.0 | 0 | 0.0 |
|  | West Midlands | 0 | 0.0 | 1 | 10.0 | 0 | 0.0 |
|  | East of England | 0 | 0.0 | 0 | 0.0 | 0 | 0.0 |
|  | London | 1 | 6.7 | 1 | 10.0 | 1 | 9.1 |
|  | South East | 2 | 13.3 | 3 | 30.0 | 2 | 18.2 |
|  | South West | 7 | 46.7 | 3 | 30.0 | 2 | 18.2 |
| **Index of Multiple Deprivation quintile\*** | 1 (1-2) | 5 | 33.3 | 2 | 20.0 | 2 | 18.2 |
|  | 2 (3-4) | 5 | 33.3 | 1 | 10.0 | 3 | 27.3 |
|  | 3 (5-6) | 1 | 6.7 | 1 | 10.0 | 1 | 9.1 |
|  | 4 (7-8) | 2 | 13.3 | 5 | 50.0 | 4 | 36.4 |
|  | 5 (9-10) | 2 | 13.3 | 1 | 10.0 | 1 | 9.1 |
| **Profession** | Advanced Care Practitioner | 1 | 6.7 | 0 | 0.0 | 0 | 0.0 |
|  | GP | 6 | 40.0 | 5 | 50.0 | 9 | 81.8 |
|  | Health and Wellbeing Coach | 1 | 6.7 | 0 | 0.0 | 0 | 0.0 |
|  | Nurse | 3 | 20.0 | 3 | 30.0 | 2 | 18.2 |
|  | Pharmacist | 3 | 20.0 | 2 | 20.0 | 0 | 0.0 |
|  | Physicians Associate | 1 | 6.7 | 0 | 0.0 | 0 | 0.0 |

\*IMD quintiles: 1=most deprived; 5=least deprived. For public participants, this is based on home postcode; for PCPs, on the postcode of the practice or service.

### Interview findings

Four themes were developed from interviews with public participants and PCPs, reflecting both experiences of existing preconception care and considerations for intervention design (Table 2).

**Table 2.** Summary of interview themes.

| **Theme** | **Description** | **Illustrative codes** |
|---|---|---|
| Preconception care is inconsistently offered and largely dependent on patient initiation | Care often depends on patients proactively disclosing pregnancy intentions or presenting with relevant clinical needs. Public awareness of available support is limited, and provision varies between professionals and settings. | Awareness of preconception health; Lack of contact with/ difficulty identifying preconception women; Lack of pregnancy preparation culture; Need for more proactive health services |
| Identifying opportunities to introduce preconception support | Participants identified routine healthcare contacts as opportunities to offer preconception support, particularly contraception consultations and LARC removal. Views differed on how proactively support should be offered – there is a need to balance wider awareness and reach with sensitivity to those not wanting to receive information. | When; Cervical screening; Community pharmacy; Initiating LARC; LARC removal; LTC reviews; Medication reviews; Mental health related consultations; Unacceptable appointments; Discussing pregnancy plans & preconception health; Sensitivity issues |
| Balancing sensitivity, personalisation and feasibility | Participants supported sensitive, optional discussions. Public participants valued personalised advice; PCPs identified constraints on delivering comprehensive support during routine consultations. | How to ask; Which patients to ask; Groups with enhanced/ unique care needs; Staffing & time constraints; Referring/ signposting to relevant services; Sensitivity issues |
| Supporting equitable and consistent delivery | Equitable reach requires attention to language, health literacy, digital access, cultural sensitivity and opportunities to engage partners. Consistent delivery depends on clearly defined professional responsibilities, resources and pathways. | Accessibility; Inclusivity; Group-specific barriers; Training needs; Need for templates & checklists; Partner involvement; Multiple PCPs |

### Preconception care is inconsistently offered and largely dependent on patient initiation

Primary care professionals (PCPs) described preconception care as largely dependent on patients proactively disclosing pregnancy intentions or presenting with a related clinical need such as difficulty conceiving. Ad-hoc discussions sometimes arose during contraception consultations, medication reviews or management of long-term conditions, and some GPs reported providing advice on folic acid supplementation, medication and health behaviours where relevant. However, recognition and uptake of these opportunities varied between professionals. PCPs (with the exception of some GPs) described limited preconception care training and difficulties identifying patients who might benefit from support through existing electronic health records.

> *“It’s not done in a structured way. It’s not done in a proactive way…the vast majority of patients…slip through the net.”* (GP)

Some public participants had independently sought information or made changes to their health without professional advice. Many had not considered approaching primary care before pregnancy, particularly if they had no existing health concerns.

> *“Because I was fit, healthy, and did not have any chronic illnesses, I did not think it was necessary to contact my GP for support or advice before becoming pregnant. In fact, I had never even considered that I should seek pre-pregnancy advice at that stage.”* (Woman, 40-44 years)

Some public participants also described positive experiences of receiving preconception advice opportunistically, for example, one recalled receiving advice about folic acid during an unrelated consultation about vitamin deficiencies, which prompted them to begin supplementation before pregnancy.

### Identifying opportunities to introduce preconception support

Both public participants and PCPs identified routine healthcare contacts, particularly contraception consultations and long acting reversible contraception (LARC) removal, as opportunities to introduce preconception support. Views on cervical screening, sexually transmitted infection (STI) consultations and pregnancy testing were more mixed.

> *“…when you’re removing contraception, I think maybe then would be a good time to ask about why you’re stopping…maybe they have pregnancy plans.”* (Man, 30-34 years)

Some participants in both groups highlighted the importance of broad awareness-raising, including through community outreach, practice communications or information made available during routine healthcare contacts. Others preferred discussions to be initiated only when relevant to the presenting issue or individual clinical circumstances. Although sending unsolicited pregnancy-related communications for all women was discussed as a way of overcoming barriers to identifying relevant patients, concerns were raised by both public participants and PCPs, particularly for younger people of reproductive age, and people experiencing infertility, pregnancy loss or other difficult reproductive circumstances.

> *“I do not think it is necessary or appropriate to send this information to every woman. For example, some women may strongly want to become pregnant but may not be able to…”* (Woman, 40-44 years)

### Balancing sensitivity, personalisation and feasibility

Participants in both groups supported normalising opportunities to discuss preconception health in a way that avoided assumptions about pregnancy intentions and sensitively considered people experiencing pregnancy loss, infertility, reproductive coercion or other difficult reproductive circumstances. A public participant suggested how clinicians might offer support while allowing patients to decline:

> *“I’m not putting a pressure on you one way or the other, but I’m in a position to help you if you’re thinking about that. Happy to not have that conversation at all if you’d rather not.”* (Man, 45-48 years)

Both groups also recognised the need for advice tailored to individual circumstances, such as medication and long-term conditions (including learning disability), mental health, previous reproductive experiences, health behaviours, ethnicity, immigration status, and safeguarding concerns. Some public participants described how even brief discussions could help identify concerns and facilitate access to appropriate support.

> *“If the GP had said to me, like, ‘Do you have any worries about getting pregnant or being pregnant?’, and then I’d said ‘Oh actually, I’m worried that when I fall pregnant, I might…struggle with my mental health’, she might have been able to signpost me at that point, from a two-minute conversation.”* (Woman, 30-34 years)

Reflecting on limited consultation time and competing clinical priorities, most PCPs considered brief advice or signposting potentially more feasible than comprehensive preconception care during routine appointments.

> *“…the asthma annual reviews themselves are quite in-depth…It’s already quite a full-on review. But yeah, is it an opportunity? It is…Even if you use that opportunity to signpost to some preconception, rather than physically, verbally, delivering it yourself.”* (GP)

### Supporting equitable and consistent delivery

PCPs emphasised that integrating preconception support into routine care would require clearer professional responsibilities, appropriate training and practical resources. Participants identified potential roles for different members of the primary care team, for example, nurses initiating discussions during contraception reviews, pharmacists providing medication advice and GPs managing more complex clinical needs. PCPs also highlighted the value of electronic prompts and templates to support consistent delivery, as well as clear pathways for further advice or referral.

> *“I think like with all things in general practice…a lot of [responsibility for preconception health] is interlinked, it’s group work. But I think initially, looking at that list [of intervention options], practice nurses, because they do a lot of the pill checks, contraceptive reviews.”* (GP)

Both groups identified barriers to equitable access to preconception support, including language, health literacy, disability, digital exclusion and unfamiliarity with UK healthcare services. Public participants emphasised the importance of accessible and translated information.

> *“The most important thing is that information and printed materials should be provided in the patient’s native language.”* (Woman, 30-34 years)

The interview findings were used to refine the candidate options concerning intervention activities and content, potential entry points, professional roles, modes of delivery and tailoring. Cross-cutting considerations were also identified regarding requirements for sensitive communication, personalisation, equitable reach and implementation within existing primary care capacity. Candidate options and considerations were taken forward for prioritisation and further development in Workshop 1 (Table 3).

**Table 3.** Development and refinement of the Co-PREPARE intervention across interviews and co-production workshops.

| **Design domain** | **Interview-informed candidate options** | **Workshop 1: prioritisation and development** | **Workshop 2a: public feedback and refinements** | **Workshop 2b: professional feedback and final refinements** |
|---|---|---|---|---|
| **What? Intervention content** | Preconception advice, health checks, medication reviews, information and referral to existing services* | Prioritised advice, general health checks and referral; developed a stepped approach | Emphasised meaningful personalised support, not signposting alone | Retained brief information and folic acid advice, with access to more comprehensive follow-up |
| **When and where? Opportunities for delivery** | When removing long-acting contraception (e.g., IUDs & implants); STI testing; after a negative pregnancy test; cervical screening; postnatal checks; medication reviews; LTC reviews | Appropriate routine general practice contacts as entry points; reproductive healthcare contacts developed as worked examples | Emphasised relevance and sensitivity to individual circumstances | Reproductive contacts risk limiting reach. Broadened proposed entry points, including long-term condition and medication reviews |
| **Who? Professional roles** | GPs; Clinical pharmacists; Practice nurses; Nursing associates; Physician associates; Assistant practitioners; Healthcare assistants; Social prescribing link workers; Community health workers; Health and wellbeing coaches; Mental health practitioners; Dieticians | Supported multidisciplinary provision with clear delineation of responsibilities | Emphasised trusted, appropriate support | Flexible professional roles for follow-up; clear guidance for booking |
| **How? Information provision and communication** | Brief advice and accessible information; concerns about unsolicited pregnancy-related messages, including sensitivity and privacy | Developed offer of text message signposting following pregnancy intention screening | Emphasised sensitivity to reproductive experiences, safeguarding and privacy, including whether pregnancy-related information could be sent safely. Raised concerns about signposting without meaningful support. | Supported text signposting following screening for interest, with accessible alternatives and clear follow-up information |
| **How? Follow-up preconception health appointments** | Personalised assessment, advice and referral according to need | Developed stepped pathway from brief initial contact to more comprehensive support if needed | Concern that offering a ‘discussion’ but immediately sending a text message could feel dismissive; prompted consideration of alternative follow-up arrangements | Favoured patient-initiated booking, with a clear offer of further support |
| **For whom? Tailoring and equitable reach** | Tailoring according to clinical, reproductive and social needs; multiple access routes and formats | Broad initial offer with more intensive support according to need | Emphasised language barriers, digital exclusion and individual preferences for accessing information and support | Printed/translated alternatives to text message and flexible follow-up |
| **What is needed? Implementation support** | Training, electronic prompts, templates, clear roles, referral pathways and sufficient capacity | Proposed integration into routine systems and wider services | N/A | Reinforced need for templates, training, booking guidance and workable pathways |

\*full options presented are shown in Table S1.

### Workshop 1: Prioritisation and co-development of intervention options

Participants ranked preconception health advice, a general preconception health check and referral to existing health promotion services highest (Table S1). Rankings reflected considerations of broadest reach, applicability, accessibility and feasibility within routine primary care, although participants emphasised that lower-ranked options were also considered valuable.

Participants identified routine healthcare contacts, including contraception consultations and LARC removal, as opportunities to offer preconception support within general practice. Postnatal checks were considered inappropriate entry points in case of recent traumatic experiences. Brief initial interactions were highlighted as more feasible than comprehensive assessments during existing consultations, with participants backing further personalised support offered according to need.

### Workshop 1: Co-development of the provisional intervention

Findings from the interviews and Workshop 1 informed nine intervention design principles (Table S2) and a provisional intervention specification comprising a very brief initial discussion, information provision and signposting, and an offer of personalised follow-up care. To address sensitivity and privacy concerns about unsolicited pregnancy-related communications, the proposed approach involved offering patients a text message containing links to trusted resources. Draft scripts and electronic consultation templates were developed to support integration into routine clinical workflows.

### Workshops 2a and 2b: refinement of the provisional intervention

Both groups broadly supported the provisional model, but suggested refinements to its wording, follow-up arrangements, entry points, and implementation requirements (Table 3).

### Acceptability, sensitivity and intervention wording

Participants supported routinely offering preconception support without assuming pregnancy intentions, using language that acknowledged its potential relevance ‘now or at some point in the future’. Public participants raised concerns that asking whether someone was ‘ready’ for pregnancy could be insensitive to those experiencing difficulties conceiving, which prompted a change to ‘Are you preparing for pregnancy…?’. Public participants also highlighted the importance of safeguarding, privacy and optional partner involvement, noting that differences in reproductive experiences, cultural expectations and individual circumstances could influence how acceptable discussions were.

### Information provision and access to personalised support

Public participants expressed concern that offering a ‘discussion’ followed immediately by text message signposting could create unmet expectations of personalised support during the current appointment. This led to a script change to offer ‘to be sent some information’ (Figure 2). Two alternative follow-up arrangements were presented in Workshop 2b: offering to arrange an appointment before sending the text message, or inviting patients to book an appointment after receiving it. PCPs expressed a strong preference for patient-initiated follow-up, which was considered to be more feasible within existing capacity, and consistent with patient choice.

**Figure 2.**
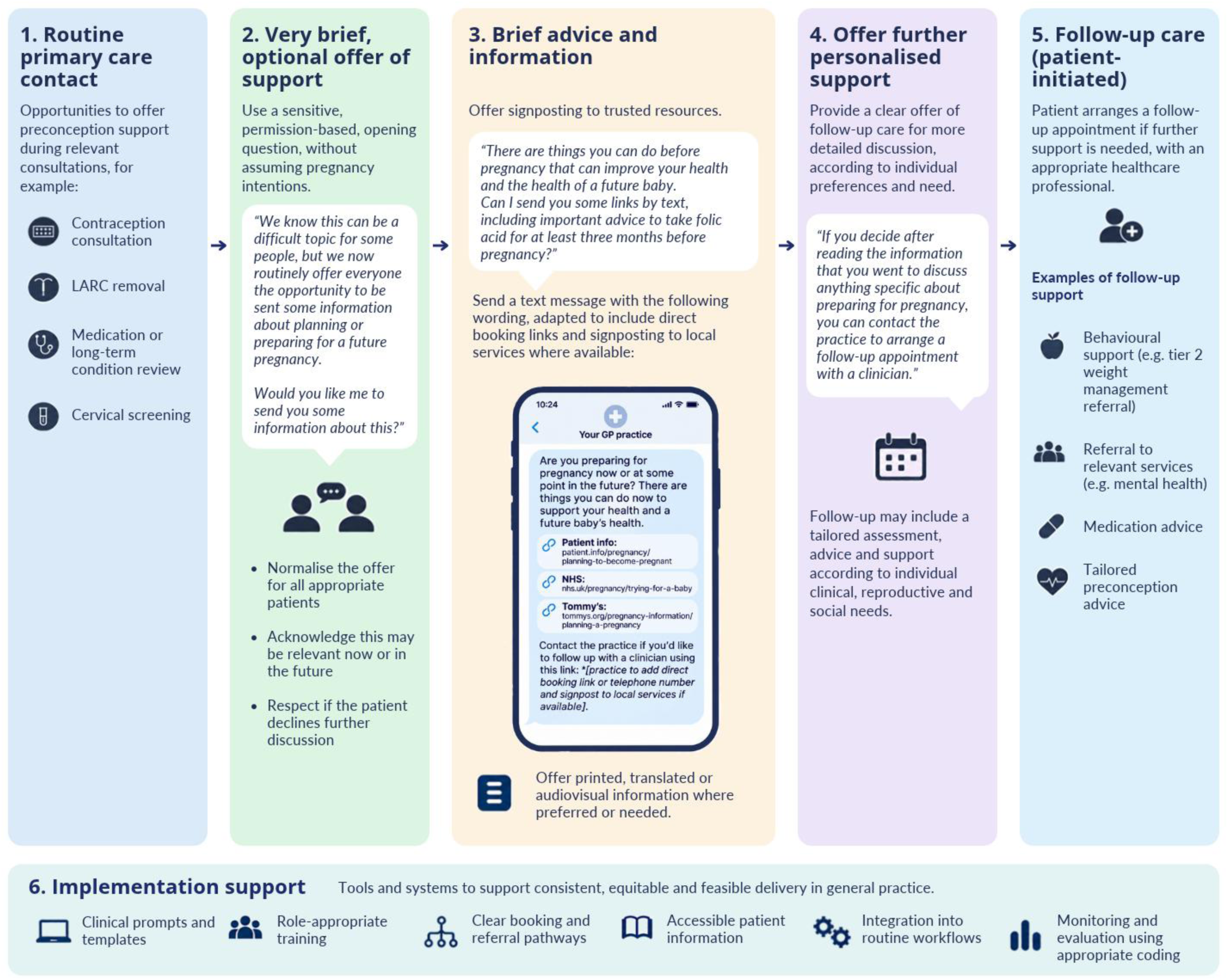
The Co-PREPARE intervention pathway* (see Box 1 and Supplementary S5 for more detail).

### Opportunities for delivery and equitable reach

PCPs queried whether reproductive healthcare contacts alone would provide sufficient population reach, particularly among men and people less likely to attend these appointments. Additional opportunities were proposed, including medication and long-term condition reviews, as well as information on practice websites and in waiting-rooms.

### Implementation requirements and accessibility

PCPs supported integrating prompts into existing electronic consultation templates (e.g., Ardens), providing staff training, and incorporating brief folic acid advice into the initial interaction. Both groups emphasised the need for accessible alternatives to text messaging, including printed and translated information. PCPs also highlighted the need for clear booking instructions to facilitate patient-initiated follow-up with an appropriate professional, tailored to local services.

### Final Co-PREPARE intervention

The final intervention comprises a very brief (52), optional offer of preconception information during appropriate routine primary care contacts. The opening offer asks whether the patient would like information about preparing for a future pregnancy, but does not require disclosure of pregnancy intentions. Core components are brief advice highlighting folic acid, signposting to trusted resources through text messaging or accessible alternatives, and an invitation to access more personalised support through patient-initiated follow-up. Scripts provided in clinical templates support delivery, and practices are encouraged to include clear booking and referral pathways and tailor information to include local services where possible. Follow-up appointments should be with primary care professionals appropriate to patient needs and local workforce arrangements. Figure 2 presents the intervention pathway, Box 1 provides suggested text to embed within clinical templates (such as Ardens) for routine appointments, and the full proposed specification is provided in Table S5.

**Box. 1.**
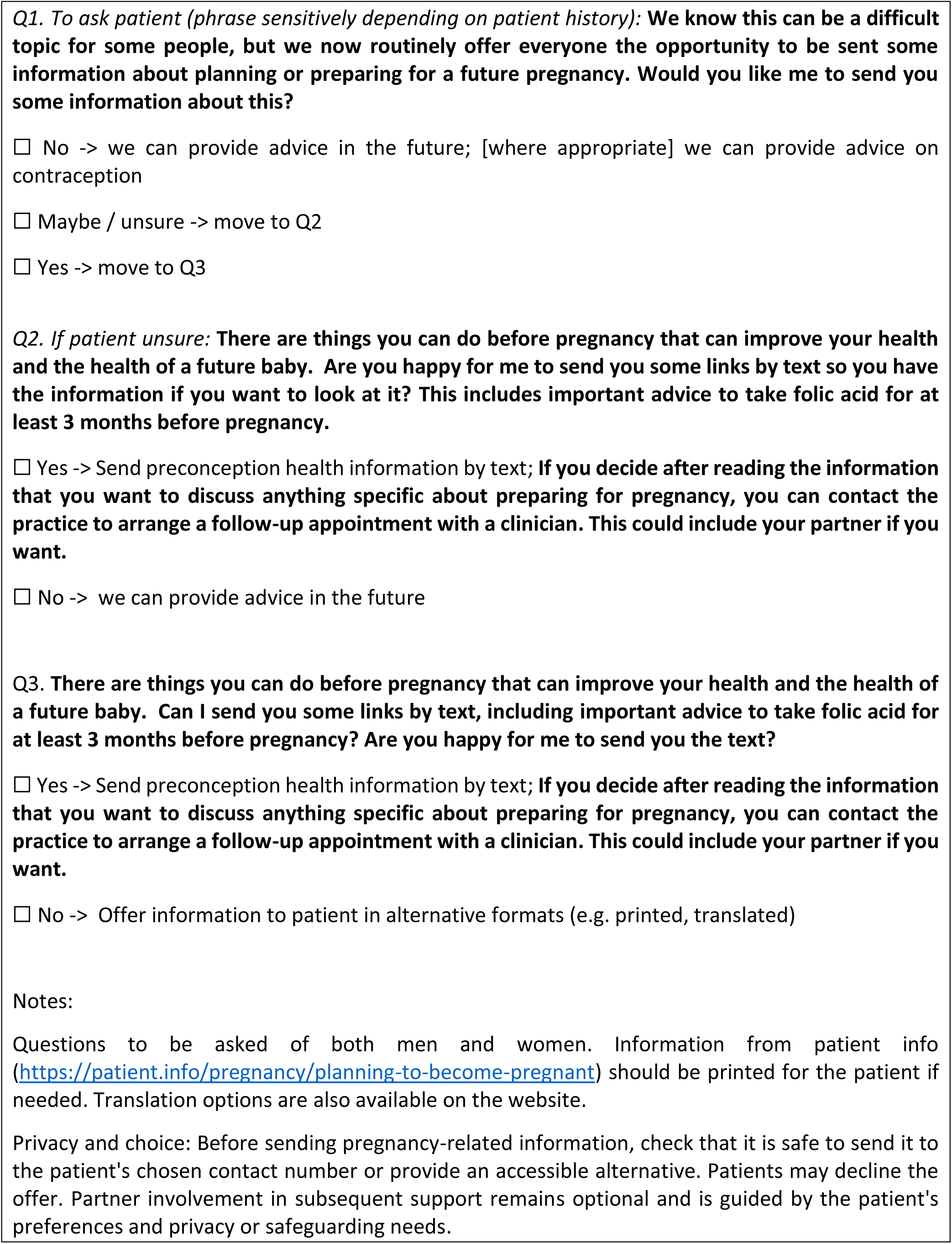
Suggested text to embed within clinical template (e.g., Ardens) for routine appointments.

## Discussion

### Summary

This co-production study informed the development of Co-PREPARE, an intervention designed to increase opportunities for preconception health support in general practice that are sensitive, personalised and feasible within routine care. Interviews and workshops with women, partners and PCPs supported expanding predominantly patient-initiated care towards proactive opportunities to offer support at appropriate healthcare contacts. The Co-PREPARE intervention comprises an optional initial interaction at relevant consultations, involving very brief information and signposting, and access to more personalised follow-up support according to individual preferences and clinical and social needs.

### Strengths and Limitations

One strength of this study is the iterative co-development of the intervention with those who may receive and deliver it, drawing on existing evidence, and a range of perspectives captured in interviews, structured prioritisation, group discussion, and successive refinement workshops. Convergence across these stages strengthens our confidence in the intervention design principles (Table S2). However, public participants expressed wishes for meaningful personalised support beyond signposting, whereas PCPs described patient-initiated follow-up as more feasible within existing capacity. The final pathway reflects a pragmatic balance between these priorities.

Although the research was undertaken in England, findings may be relevant to other similar primary care systems. Self-selecting participants may have had greater interest in preconception health than the wider population or workforce, which could potentially lead us to overestimate the acceptability of the intervention. Although purposive sampling enabled the inclusion of participants from diverse socioeconomic, ethnic and geographical backgrounds, public participants were predominantly university educated, aged 30 years or older, and most expressed a desire for (more) children. Participants may therefore have been more engaged with preconception health than younger individuals who may not yet have considered parenthood. Further research with younger people and those who do not intend to have, or are unable to have, children would help ensure that intervention messaging is relevant to a wider population. PCPs in workshop 2a were predominantly GPs, potentially limiting the perspectives of practice nurses and pharmacists.

### Comparison with existing literature

Our findings are consistent with previously identified barriers to preconception care, including low public awareness, limited consultation time, insufficient training and resources, unclear professional responsibilities, and fragmented referral pathways (18, 26, 42, 53, 54). Awareness of preconception care and its importance may influence whether patients perceive opportunistic discussions as acceptable and useful (46). Wider practice communications, such as practice websites and waiting-room materials, could therefore complement the Co-PREPARE intervention. Discussions should be optional and trauma-informed (55), with recognition of sensitive reproductive experiences (56).

Co-PREPARE aligns with recent UK consensus work proposing a modified Ask-Advise-Assist approach in healthcare consultations, comprising brief screening, initial advice and signposting, and follow-up where appropriate (39). Co-PREPARE complements this work through iterative co-production of the practical arrangements for offering support during routine primary care contacts. Its contribution concerns sensitive initiation without assumptions about pregnancy intentions, together with the templates and pathways needed to support implementation.

Although the COM-B model informed data collection rather than intervention design, Co-PREPARE incorporates elements that may address capability, opportunity and motivation (57). For people of reproductive age, information and personalised support may enhance capability. Proactive delivery creates opportunities to engage and may increase the salience of preconception health. For PCPs, prompts, templates, resources and integration into existing workflows may support capability and opportunity, consistent with the enablement and environmental restructuring functions of the Behaviour Change Wheel (57).

The Co-PREPARE intervention attempts to contribute to efforts to address inequalities in preconception and maternity care (4). Previous research has identified differing expectations about responsibility for initiating preconception discussions. Patients often expect healthcare professionals to raise the topic, whereas many professionals consider this the patient’s responsibility (46). Relying on patient-initiated consultations or a single routine contact for initiating discussion may exclude people who are less likely to access routine or reproductive healthcare services, such as those from minoritised ethnic groups or experiencing socioeconomic deprivation (36, 58). Co-PREPARE aims to address these barriers by proactively offering support across multiple routine contacts (including contraception consultations, LARC removal, cervical screening, medication reviews and long-term condition reviews) rather than relying on individuals to recognise a need for and independently seek preconception care (26, 59, 60). A stepped approach means the level of follow-up support can vary according to individual clinical and social needs. Providing information in different formats, including translated materials, printed resources and visual or audiovisual information where appropriate, may help to address further barriers associated with language, literacy, disability, and digital exclusion (19). However, increasing access to preconception advice does not necessarily overcome barriers to acting on that advice. For example, information about folic acid may improve knowledge but does not address financial constraints or other barriers to taking supplements. Reducing inequalities in preconception risk factors will still require wider action on their social and structural determinants.

### Implications for policy, practice and future research

Co-PREPARE complements wider UK efforts to improve preconception health and reduce disparities. General practice represents one component of a broader preconception health system, encompassing community pharmacy, sexual health, health promotion, specialist and community services (61, 62), education, and national policy interventions, such as fortification of flour with folic acid (63, 64).

Clinical prompts and templates (Supplementary section S5) are required to support implementation, alongside accessible information, clear professional roles and referral pathways, and PCP training. The reported lack of formal commissioning, financial incentives and service evaluation requirements among existing preconception care services (29) highlights the need for sustainable resourcing and monitoring. Delivery should also align with evolving clinical guidance, including GLP-1 prescribing before pregnancy (65).

Future feasibility work should assess the acceptability and delivery of the intervention, including differential reach and uptake across population groups, engagement with follow-up support and potential unintended consequences of routinely raising preconception health. Consistent primary care coding could support monitoring of intervention delivery and reach. Finally, future evaluation of Co-PREPARE should examine effects on preconception behaviours and, where feasible, pregnancy and perinatal outcomes.

## Other information

### Ethical approval

The study received ethics approval from the University of Bristol Faculty of Health Sciences Research Ethics Committee (FREC); reference 25946, and did not require Health Research Authority approval (IRAS Project ID 345027). All participants provided written informed consent prior to participating in the study, in accordance with the Declaration of Helsinki.

## Data Availability

Anonymized interview transcripts will be deposited in the University of Bristol Research Data Repository as a restricted access dataset, in accordance with participant consent. Due to ethical and confidentiality considerations, the data will not be made publicly available. Access may be granted to bona fide researchers following application to and approval by the University of Bristol Research Data Service, subject to the relevant ethical and institutional governance requirements and the signing of a Data Access Agreement by the applicant host institution.

## Acknowledgements

We would like to thank the following organisations for supporting recruitment to this study: NIHR Research Delivery Networks, Community Connexions, Caafi Health, Tommy’s, Friends Families and Travellers, LGBT Mummies, the Fatherhood Institute, Mothers for Mothers, and Supported Independence. We thank all members of the public and primary care professionals who participated in the study. We are also grateful to Niccola Hutchinson-Pascal and colleagues at the Co-production Collective for their support with Workshop 1, and to Esther Makama and members of our public advisory group for their contributions to study design.

ChatGPT 6.2 (OpenAI) was used to generate and refine the visual representation of the Co-PREPARE intervention development process (Figure 1) and the intervention pathway (Figure 2), based on content and specifications supplied by the authors. The authors reviewed the final figures for accuracy and take full responsibility for its content. The tool was also used to suggest edits to author-written text to improve conciseness and meet the journal’s word limit. All outputs were critically reviewed by the authors, who take full responsibility for the accuracy and integrity of the final manuscript and figures.

