## Supplementary file for "Co-production of a UK primary care preconception health intervention: the Co-PREPARE study"

### Supplementary data

S1: Detailed recruitment, sampling, interview and workshop procedures, including NGT-informed ranking and Framework Method
S2: Interview topic guides
S3: Deductive codes applied to interview data
S4: Table S1: Workshop ranking results and Table S2: Principles to inform preconception health primary care interventions and implications for practice from the Co-PREPARE Study
S5: Full TIDieR intervention specification (Table S3), proposed text message template
S6: Consolidated Criteria for Reporting Qualitative Research (COREQ) checklist

#### S1: Detailed recruitment, sampling, interview and workshop procedures, including NGT-informed ranking and Framework Method

##### Study design

Intervention development was informed by the MRC framework for developing and evaluating complex interventions (47), with the stakeholder engagement and co-production process additionally informed by Hawkins et al.'s three-stage framework for co-production and prototyping of public health interventions (48). The first stage comprised review of existing evidence and qualitative interviews with women, partners and primary care professionals (PCPs) to identify candidate intervention components, delivery opportunities and implementation considerations. These findings informed two sequential co-production workshops. Workshop 1 explored and used a ranking exercise to prioritise candidate intervention activities, delivery opportunities and professional roles. Findings were synthesised by the research team into a provisional intervention model and draft materials, which were returned to stakeholders in Workshop 2a (women and partners (‘public participants’)) and 2b (PCPs) for further refinement, with particular attention to acceptability, feasibility, intervention content, delivery processes and implementation within routine primary care.

##### Interviews

##### Participant sampling and recruitment

###### *Members of the public*

We collaborated with a diverse range of research engagement networks and community organisations with strong connections to diverse and underserved communities nationwide, to promote the research involvement opportunity through digital, print and social media and verbally to their networks. This included a research engagement network for minoritised ethnic groups and low-income households (Community Connexions & Caafi Health), and support organisations for pregnant women and people (Tommy’s), Gypsy, Traveller and Roma communities (Friends Families and Travellers), LGBT+ mothers and partners (LGBT Mummies), fathers (Fatherhood Institute), and people with complex needs including mental ill-health (Mothers for Mothers) and addiction (Supported Independence).

Prospective participants were asked to express interest in the study using an online form, by email, post or telephone, with the option of translation and in-person support from collaborating organisations. The form asked for: age, sex, gender, ethnicity, asylum seeker/refugee status, household income and reproductive history, for eligibility checks and purposive sampling of inclusion groups with greater preconception support needs (8, 11-13, 66, 67) and lower primary care registration rates (e.g., recent migrants (68, 69)). Women and women's partners (people of all genders aged 18-48 years, with and without children) were purposively sampled to maximise diversity across socio-demographic and reproductive characteristics. We contacted selected prospective participants about the opportunity to take part in an interview using the contact information they provided. The study’s information sheet and consent form were included as part of this correspondence. For interviews, we aimed to include at least 10 participants in each grouping of these two groups (20 overall). This was informed by guidance that qualitative datasets involving 10 interviews or fewer are conducive to theme development where participant groups are homogenous (e.g., in terms of demographics), but that larger participant groups are needed when there is greater diversity within the wider population of interest(70).

##### *Primary care professionals*

Primary care professionals were recruited through NIHR Research Delivery Networks across England, who promoted the research involvement opportunity to primary care practices and professionals nationwide. Prospective participants were asked to contact the study team to express interest and indicate their profession, years of post-qualification experience and the primary care service or centre at which they practice. This enabled us to assess eligibility and purposively sample primary care professionals who had varied roles and experience, and who practised in primary care centres that are diverse with respect to the rurality and deprivation of their locality and the sociodemographic makeup of their patient base.

#### Data collection

We developed candidate options for key intervention design considerations, including who would deliver the intervention, where and when it would be delivered (including potential healthcare encounters), how it would be delivered, intervention procedures and materials, and whether and how it should be tailored to particular groups or contexts (71). Candidate options were informed by existing literature (1, 17, 22, 26). We developed semi-structured interview topic guides to explore the acceptability and feasibility of these candidate options, relevant contextual factors, barriers to delivering and accessing preconception care, and potential solutions. The topic guides were informed by the Capability, Opportunity, Motivation-Behaviour (COM-B) model (57) to ensure consideration of factors that could influence the delivery and uptake of the intervention. Our Expert and Public Advisory Groups reviewed the topic guides and suggested additions and refinements.

We conducted in-depth, one-to-one interviews with PCPs and public participants. Alongside discussion of the candidate options, participants were encouraged to suggest alternative approaches and to explore intervention considerations for which there was limited existing evidence (72), including tailoring, training needs and delivery formats (e.g., digital or in-person; individual, couple or group-based). Reflection was also encouraged on experiences of pregnancy planning, pregnancy and preconception care (public participants) and on experiences in providing sexual, reproductive and preconception healthcare (PCPs). Participants were offered an online (Microsoft Teams), in-person or telephone interview following informed consent. MPD conducted all interviews.

We reimbursed all women and partner participants at the rate of £30/hour. Primary care professionals were reimbursed using their hourly pay rates.

Interview findings were used to refine the candidate intervention options and identify additional design considerations for discussion and prioritisation during the first co-production workshop.

#### Co-production workshops

##### Participant sampling and recruitment

Fourteen members of the public (7 women and 7 men) and 44 primary care professionals were invited to take part in the first workshop. Participants were purposively recruited from primary care professionals (N=92) and members of the public (N=576) who had previously expressed an interest in taking part in the research through the study's online Expression of Interest form (see details above). Prospective participants received the study information sheet and consent form by email and provided written informed consent before participation. See Table 1 for details of those who participated in each workshop. In workshop 2a, four participants (57%) were new to the study, i.e., had not taken part in interviews or workshop 1; in workshop 2b, six participants (55%) had not taken part in interviews or workshop 1.

##### Data collection

We held three online co-production workshops (workshop 1 was two hours and workshop 2a and 2b were both one hour) to progressively develop and refine the intervention, informed by the candidate intervention options and design considerations identified through the interviews.

Workshop 1 used a structured consensus-building process informed by Nominal Group Technique (50). At the beginning of the workshop, participants independently ranked the interview-derived intervention options using drag-and-drop ranking. Ranking scores were aggregated and presented to participants to indicate the group's relative priorities. In mixed small groups of public and PCP participants (n=4-6), participants then discussed whether they agreed with the rankings, the reasons underlying their preferences, and the feasibility and accessibility of different options. They also considered what would be required to implement the higher-ranked intervention activities within UK primary care. Discussions were visually recorded by a note-taker using Flinga boards and followed by facilitated whole-group discussion (audio-recorded) to consolidate and integrate group perspectives.

Subsequent structured discussions considered when and where intervention activities could be delivered and which members of the primary care workforce would be best placed to deliver them. Participants considered a series of potential healthcare touchpoints and professional groups derived from the interview findings, and could suggest additional options. The ranking exercise was considered alongside these qualitative discussions to inform intervention development, rather than used as a standalone basis for selecting intervention components.

Following Workshop 1, the research team synthesised the interview and workshop findings to develop a provisional intervention specification and associated materials, structured using the Template for Intervention Description and Replication (TIDieR) (71). These were taken forward to two separate Workshop 2 sessions, one (workshop 2a) with public participants and one (workshop 2b) with PCPs, for further co-production and refinement. The workshops explored unresolved aspects of the intervention design, including its content and wording, appropriate opportunities for delivery, professional roles, tailoring, follow-up pathways, and supporting materials. Findings from both workshops were subsequently synthesised to refine the intervention specification and associated resources.

#### S2: Interview topic guides

##### *S2a: Interview topic guide for interviews with primary care professionals*

1. **Participant role**

**Introduction**: Just to provide some background information, please could you tell me a bit about your **role** within primary care and what it **involves**?

- **How long** have you been in this role?

- Do you have any specific **roles** in relation to **contraception** and **sexual and reproductive health** *for patients of reproductive age (18-48 years)?*

    - *If applicable*: Do you do **any of the following** as part of your role: remove long-acting reversible contraception, test for sexually transmitted diseases, pregnancy testing, or cervical screening?
    - Do you currently provide any specific **services or support for preconception health**, over and above usual primary care services?

2. **Discussing pregnancy intentions and preconception health**

***Introduction**: Now I’ll be asking you about discussions with reproductive-age patients about their pregnancy plans and intentions and how to improve their health before pregnancy.*

In your current role, do you have any experience in **asking** patients **about their pregnancy intentions and plans** for avoiding or preparing for pregnancy?

- *If yes*: Are there particular patient **encounters or appointment types** where you’re **more likely** to ask this?
    - *If yes*: What tends to be the ‘**trigger**’ for asking this? (e.g., medication reviews)
    - *If yes*: **How** do you ask this? Is there a particular **phrasing** you use?

        - *If yes*: How do these patients **respond** when you ask them this?
        - Are there any things that **facilitate** you asking about pregnancy intentions?
    - *If no*: What tends to **prevent you** from doing this? Are there **barriers** to asking about this?

- Do patients ever make their pregnancy intentions known to you or ask for **support or advice** about how to improve their **pre-pregnancy health**, **without prompting**?
    - *If yes*: **When** does this tend to happen (e.g., **which appointments**)? What’s the ‘trigger’?
    - **What** support or advice did they seek?

- **What do you say to** patients who indicate that they are (or are possibly) **thinking of becoming pregnant,** or ask for preconception advice or support?

    - What **advice or support** do you give?

- **How confident** would you feel in giving advice based on a patient's stated pregnancy intentions? Are you equally confident with both contraception and pregnancy preparation support, or more confident with one or the other?

- Do you feel that knowing patients’ pregnancy intentions can/could lead to **useful discussions**?

    - Do you feel it should be **standard** to ask reproductive-age patients about their pregnancy intentions in any primary care appointments?
        - **Which appointments**/why not?

- Do you **ever raise the topic of preconception health** when a patient hasn’t explicitly asked about it?

    - *If yes*: What tends to be the ‘**trigger**’ for this? *[awareness of pregnancy intentions or any other reasons?]*
    - *If yes*: Are you **more likely** to raise the topic of preconception health in particular patient **encounters or appointments**, compared to others?
    - *If yes*: What does the preconception advice/support you provide **involve**?
        - Which **preconception risk factors** do you discuss as part of this advice and support (where applicable)? *[e.g., alcohol, smoking, drug use, obesity, folic acid, medications, stress/mental ill health]*
        - Could you tell me about the **last time** you **discussed** (anything related to) **preconception health** with a patient?
            - **How** did the discussion **come about** and what did it **involve**?
            - Did anything make that discussion more or less **successful/effective** for you or the patient?

        - Would **anything else** have **helped** you or the patient in that situation?
      - Are there any particular **information (re)sources** that have informed the preconception advice and support you provide? In what ways?
      - Have you ever received any **support or training** on how to provide preconception advice and support?
        - *If yes*: **What** did this support or training **involve**? Did you find it **helpful**?
  - *If no*: Are there any patient **encounters or appointments** in which you feel it *may* be **relevant** to raise the topic of preconception health?
    - What sort of preconception **advice and support** *could* you provide as part of these encounters or appointments? **What** do you think preconception advice and support ***should* encompass**?
- Do you feel it is **within the remit** of your job role/primary care to provide preconception advice and support (through primary care services)?
    - **Why** (not)?
    - *If yes*: routinely to all patients of reproductive age?
  - *If yes*: Before I ask you about some specific options for this, I wondered if you have any **initial thoughts** on how or when this could be done?
    - **i.** Are there **particular appointments** where it would be **more appropriate** to ask this?
  - SHARE SCREEN WITH ***Error! Reference source not found.*** IF RELEVANT: Looking at the ‘**when**’ column of the **table** I sent you before the interview, do you feel any of the four types of primary care appointment listed *(removing long-acting contraception such as IUDs and the contraceptive implant, testing for sexually transmitted diseases, pregnancy testing with a negative result, and cervical screening)* would be (particularly) **appropriate/suitable** for asking about pregnancy plans and raising the topic of pre-pregnancy health?
    - Do any of these seem **inappropriate** or **less practical/feasible**? Why?
  - Would it be **(more) appropriate** to provide preconception health advice and support during **any other primary care encounters** and appointments?
  - Are there appointments where it would **not be appropriate** to ask patients about their pregnancy plans?
  - Are there any **other ways of asking patients about their pregnancy intentions** and providing preconception health advice and support which could fit into your work?
    - *E.g., patients filling out forms before appointments, in the waiting room, when patients with the practice or during medication reviews*
    - Are there any **groups of patients** who would be more appropriate or less appropriate to ask this?
    - **How** should primary care professionals ask this? Are there particular words they should use?
    - Do you feel that asking this question could lead to **useful discussions**?
      - What might this discussion look like?

  - Would it be appropriate to **send information** about preconception health to **all patients** registered with a GP practice, or **invite** all adult female patients (and their partners) to come and discuss this with a primary care professional?
    - **Why** do you say that/why not?
    - **Which patients** should be sent this information/invited to this?
      - Prompt: Would this only include patients within a certain **age range**?
    - Are there **any patient groups** who should be **excluded** from receiving this information/these invites?
      - Prompt: Do you think women and couples who have recently experienced a **pregnancy loss** should be included in this?
- **ii.** What **types of support** do you think primary care should provide to patients who wish to get pregnant, to improve their health before pregnancy?
  - Looking at the at the ‘**activities**’ column of the table I sent you, what do you think of the options listed?
  - Do you think any of these activities would be **inappropriate** or **unacceptable** to patients or the primary care workers involved? Are there any you think would be particularly **acceptable,** or worth doing?
    - *Prompt (if needed): ask their views on each option individually*
  - Do you think any of these options might be **more or less feasible** to introduce in primary care? Why?
  - Are there any **other ways of promoting preconception health** through primary care that might be worth considering?
  - What **health and lifestyle factors** should be covered by this advice and support? *[e.g., alcohol, smoking, drug use, obesity, folic acid, medications, stress/mental ill health]*
  - Are there any particular **information resources** that should be included with this advice and support?
- **iii.** Now looking at the **‘Who’** column, do you feel it would be **less acceptable or less feasible** for any of the primary care professional groups listed to provide preconception health advice and support *as part of their role*? Why so?
  - Would any of these professional groups be particularly **well-suited** to providing preconception health advice and support? *Why do you say that?*
  - Are there **any other** primary care professional groups that might be worth considering but aren’t yet listed? *Why do you say that?*
  - Do you think any of these groups would require any **support or training** to help them provide this preconception advice and support (effectively)? What might that look like?
- iv/v. Now looking at the ‘**where’** and ‘**how**’ columns, do you have any thoughts on whether preconception health advice and support should be provided to patients **in person, online, or over the phone**?
  - Does that apply to **all patient groups** or are there any who might need a **different approach**?

    - Do you feel this advice and support should be **provided individually** to women, to couples - where women have a partner - or to groups of women or couples together?
- **Tailoring**: Are there **any groups** of women or couples who might need additional preconception advice and support, or support that is tailored to their unique needs/circumstances?
    - **Who**? **How** should this advice and support be **adapted** to them?
- Are there any groups who might **face barriers** to receiving this support through primary care?
    - Would anything **help** to address and **overcome** these barriers?
- Is there **anything else** that might help to improve how pre-pregnancy care is provided through primary care? In other words, what might **help or enable** primary care teams to provide this advice and support?
    - What might **prevent** primary care professionals from providing this advice and support, or make it **challenging** for them to do so?

We are also hoping to **evaluate** how this preconception advice and support is provided through primary care

    - Are there any particular **questions** you think we should look at as part of this? *E.g., to capture: how well this advice and support is **being delivered**, its **impacts on patients**, and **clinicians’ experiences** of providing this support*

#### End

### *S2b: Interview topic guide for interviews with members of the public (women and partners)*

#### 1. Background and personal circumstances

**Introduction**: Just to provide some background information, please could you tell me whether you have any **experience of pregnancy or trying to get pregnant**?

- Have you or your partner **ever been pregnant**, or tried to get pregnant?
  - Were your pregnancy/ies **planned**?
  - Did you (/your partner) make any **health or ‘lifestyle’ changes** before your pregnancy(ies)/when trying to get pregnant?
    - Prompt: e.g., did they stop smoking, reduce their drinking or start taking folic acid?
    - Probe: Can you remember **why** you/they made those changes?
    - *If partner*: Did you support them in making any of these changes? How?
  - Were any **healthcare workers aware** that you/your partner were trying to get pregnant?
    - *If no*: Would you have **liked** any healthcare workers to know or be involved at that point?
      - Was there any reason you didn’t talk to them before your pregnancy?
    - *If yes*: Which healthcare workers?
      - Did you/your partner **make them aware** of this, or did the healthcare worker **ask**?
      - **When** did this happen (e.g., what type of **appointment**)?
      - **How** did they ask this/mention this to the healthcare worker?
      - What did the **health worker say or do** when you/your partner told them you/they were thinking of becoming pregnant?
      - Did you/your partner find this **helpfu**l?
      - Did this **lead to** you/your partner making any changes to your/their **health or ‘lifestyle’** before pregnancy?
    - Was there **any other advice or guidance** you/your partner would have liked to receive during this encounter, or **anything you would have changed** about it?

- Do you feel that you **know much about** health before pregnancy, why it’s important and how to improve it?
  - *If yes*: Could you say a bit about **what you know** about this topic?
    - What **information sources** have made you more aware of this?
  - *If no*: Some evidence suggests that things like taking folic acid supplements, physical activity, body weight, diet and smoking in the time before pregnancy might affect whether a woman has a healthy pregnancy and baby. There is also some evidence that the health of fathers before conception can impact this too.

#### 2. Discussing pregnancy plans and providing pre-pregnancy support in primary care

**Introduction**: Now I’ll be asking you about whether and how pregnancy plans and pre-pregnancy health should be discussed in primary care

- Do you think primary care workers should **ask** patients who could get pregnant **about their pregnancy plans**, and discuss pre-pregnancy health with those who say they are considering a future pregnancy?
  - *If no*: Why not?
    - Are there any patient **appointments** where it *may* be **relevant** to raise the topic of preconception health?
      - *If yes*: What sort of preconception **advice and support** *could* be provided as part of these appointments, to those who say they are considering a future pregnancy?
  - *If yes*: Before I ask you about some specific options for this, I wondered if you have any **initial thoughts** on how or when this could be done?
    - **i.** Are there **particular appointments** where it would be **more appropriate** to ask this?
    - SHARE SCREEN WITH ***Error! Reference source not found.*** IF RELEVANT: Looking at the ‘**when**’ column of the **table** I sent you before the interview, do you feel any of the four types of primary care appointment listed *(removing long-acting contraception such as IUDs and the contraceptive implant, testing for sexually transmitted diseases, pregnancy testing with a negative result, and cervical screening)* would be **appropriate/suitable** for asking about pregnancy plans and raising the topic of pre-pregnancy health?
      - Do any of these seem **inappropriate** or **less practical**? Why?
      - Would it be **(more) appropriate** to provide pre-pregnancy health advice and support during **any other primary care encounters** and appointments?
      - Are there appointments where it would **not be appropriate** to ask patients about their pregnancy plans?
      - Are there any **other ways of asking patients about their pregnancy plans** and providing pre-pregnancy advice and support that might be worth considering? *E.g., patients filling out forms before appointments, in the waiting room*
      - Are there any **groups of patients** who would be more appropriate or less appropriate to ask this?
      - **How** should primary care professionals ask this? Are there particular words they should use?
      - Do you feel that asking this question could lead to **useful discussions**?
        - What might this discussion look like?
    - Would it be appropriate to **send information** about pre-pregnancy health to **all patients** registered with a GP practice, or **invite** all adult female patients (and their partners) to come and discuss this with a primary care professional?
      - **Why** do you say that/why not?
      - **Which patients** should be sent this information/invited to this?

                - Prompt: Would this only include patients within a certain **age range**?
        - Are there **any patient groups** who should be **excluded** from receiving this information/these invites?
            - Prompt: Do you think women and couples who have recently experienced a **pregnancy loss** should be included in this?
    - **ii**. What **types of support** do you think primary care should provide to patients who wish to get pregnant, to improve their health before pregnancy?
        - Looking at the ‘**activities**’ column of the table I sent you, what do you think of the options listed?
            - Do you think any of these activities would be inappropriate or **unacceptable** to the patients involved? Are there any you think would be particularly **appropriate,** or worth doing?
                - *Prompt (if needed): ask their views on each option individually*
            - Are there any that might be **easier** to introduce in UK primary care?
            - Do you think any of these options might be **more difficult** to introduce in UK primary care? Why?
            - Are there **any other ways of providing advice and support** for improving health before pregnancy through primary care that aren’t listed here, that might be worth considering?
        - What **health and lifestyle factors** should be covered by this advice and support? *[e.g., alcohol, smoking, drug use, obesity, folic acid, medications, stress/mental ill health]*
        - Are there any particular **information resources** that should be included with this advice and support?
- **iii**. Now looking at the ‘**who’** column, do you think it would be **difficult or less acceptable for any of these** primary care staff groups listed here to provide pre-pregnancy health advice and support *as part of their role*? Why so?
    - Would any of these professional groups be particularly **good** at providing pre-pregnancy health advice and support?
    - Are there **any other** primary care professional groups that aren’t yet included who might be worth considering for this? *Why so?*
    - Do you think any of these staff groups would require any **support or training** to help them provide this pre-pregnancy health advice and support? What might that look like?
- **iv/v**. Now looking at the ‘**where’** and ‘**how’** columns, do you have any thoughts on whether pre-pregnancy health advice and support should be provided to patients **in person, online or over the phone**?
    - Does that apply to **all groups** of women and couples, or are there any who might need a **different approach**?
    - Do you feel this advice and support should be **provided** to women **on their own**, to couples together (where women have a partner), or to **groups** of women or couples together?

  - **Tailoring**: Are there **any groups** of women or couples who might need **additional support**, or advice and support that is tailored to their unique needs/circumstances?
    - **Who**? How should this advice and support be **adapted** to them?
  - Are there any groups who might **face barriers** to receiving this support through primary care?
    - Would anything **help** to address and **overcome** these barriers?
- Is there **anything else** that might help to improve how pre-pregnancy care is provided through primary care? In other words, what might **help or enable** primary care workers to provide this advice and support?
  - What might **prevent** them from providing this advice and support, or make it **challenging** for them to do so?

We are also hoping to **evaluate** how pre-pregnancy health advice and support are provided through primary care.

- Are there any **questions** you think we should look at as part of this? E.g., to capture: how well this advice and support is **being delivered**, and its **impacts on patients**.

**End**

#### S3 Deductive codes applied to interview data

i. Background (women & partners)
   a. awareness of preconception health
   b. perceived importance of preconception health
   c. preconception health changes
   d. preconception health information sources
   e. preconception healthcare involvement (actual vs desired)
   f. pregnancy (planning) experience
   g. pregnancy plans/intentions

ii. Background (primary care professionals)
   a. primary care role
   *b.* practice functions *[e.g., the services the participant’s practice provides]*
   c. confidence in discussing preconception health
   d. (experience of) discussing patients’ pregnancy plans & preconception health
   e. preconception care remit (perceived/actual)
   f. preconception health resources (use of/access to)
   g. preconception health training (interest in/actual)

iii. Exploring pregnancy plans
   a. previous experience (of asking/being asked)

   b. how to ask
   c. which patients to ask

iv. When
   a. removing LARC
   b. testing for STDs
   c. pregnancy testing
   d. cervical screening
   e. sending mass information or invites to patients
   f. unacceptable appointments/encounters
   *g. other*

v. Which patients (to include/exclude)
   a. age range

vi. Activities
   a. printed materials
   b. online resources
   c. health promotion services
   d. support groups
   e. advising patients
   f. prescribing/offering supplements
   *g. other*

vii. Which risk factors

viii. Who
   a. GPs
   b. practice nurses
   c. clinical pharmacists
   d. physician associates
   e. healthcare assistants
   f. social prescribers
   g. community health workers
   h. other

ix. Training needs

x. Where
   a. in person
   b. online
   c. telephone

xi. To whom

   a. couples vs individually
   b. men

xii. Patient needs
   a. group-specific barriers
   b. groups with enhanced/unique care needs

xiii. Preconception care barriers

xiv. Preconception care facilitators

xv. Evaluation questions *[Qs that should be addressed in an evaluation of primary care-based preconception care - e.g., how support is being delivered, impacts on patients]*

### S4 Table S1: Workshop ranking results and Table S2: Principles to inform preconception health primary care interventions and implications for practice from the Co-PREPARE Study

#### Table S1: Workshop 1 ranking results

| Ranked options (highest ranked first) | Rationale from workshop 1 discussions and notes |
| --- | --- |
| 1. Advising patients on pre-pregnancy health and how to improve it | Most universally applicable across patients and consultation types; provides an opportunity to raise awareness, offer brief advice and encourage behaviour change. Advice can be personalised by tailoring to individual circumstances, with signposting to further information and support. |
| 2. Offering patients a general health check before pregnancy | Enables identification of individual health needs and risk factors, including medication and long-term condition management, and provides opportunities for personalised advice and support. More comprehensive assessments may require a dedicated follow-up appointment rather than being incorporated into an existing consultation. |
| 3. Referring patients to health promotion services relevant to pre-pregnancy health (e.g., weight management services) | Builds on existing services and expertise (e.g. smoking cessation and weight management), enabling patients to access more intensive or specialist support according to need while reducing the requirement for GPs to deliver all aspects of preconception care themselves. |
| 4. Giving patients folic acid/micronutrient supplements | Concerns about the cost of supplements and the potential for prescriptions to be more expensive for patients than purchasing supplements over the counter. Direct provision of supplements was suggested as potentially particularly beneficial for people experiencing socioeconomic disadvantage. |
| 5. Sharing printed or online materials on how to improve pre-pregnancy health (e.g., NHS webpage or leaflet) | Potential limitations in accessibility associated with language, literacy and digital exclusion. Some participants preferred face-to-face advice. However, others considered information provision a ‘quick win’ with the potential to reach a large proportion of the population and suggested it should have been ranked higher. |
| 6. Referring patients to support groups for improving pre-pregnancy health | Variable local availability of support groups and recognition that group-based support may not suit everyone. However, some participants felt this option should have been ranked higher, particularly given the potential benefits for people without existing social or family support. |

#### Table S2: Principles to inform preconception health primary care interventions and implications for practice from the Co-PREPARE Study

| General principle | Co-PREPARE co-production perspectives | Change needed in primary care (implication for practice) | Co-PREPARE intervention details |
| --- | --- | --- | --- |
| **Sensitive, acceptable and person-centred** | Participants suggested that preconception health should be discussed without assuming that someone wants or is able to become pregnant. Discussions highlighted the need for primary care professionals to recognise fertility experiences, pregnancy loss or trauma, issues around safeguarding and privacy, cultural sensitivities, and preferences around partner involvement. | **Normalise:** normalise the opportunity to discuss preconception health, not assumptions about pregnancy intentions.<br><br>**Preconception communication**: use sensitive, open questions at appropriate contacts; make further discussion optional; allow opt-out; avoid blanket assumptions based on age, sex or reproductive status; offer rather than require partner involvement. | **Very brief intervention** begins with a neutral, open and sensitively worded question during an appropriate contact: *We know this can be a difficult topic for some people, but we now routinely offer everyone the opportunity to be sent some information about planning or preparing for a future pregnancy. Would you like me to send you some information about this?* Patients can decline discussion.<br><br>A positive response triggers the **offer of a text message** with signposting and (if capacity allows) **further discussion** according to their concerns and preferences and service capacity. |
| **Personalised and proportionate to need** | Workshop participants supported tailored advice and general advice plus escalation for complex cases; a very brief question followed by an additional appointment where required was also explicitly discussed and supported if | **Provide:** provide very brief information or advice initially, followed where needed by a dedicated preconception appointment which might include medication review, behavioural support or specialist referral according to pregnancy | **Ask:** Sensitively offer an opportunity to receive information about preparing for a future pregnancy, without making assumptions.<br>**Advise:** Briefly highlight the importance of preconception health, including folic acid supplementation, and offer to share trusted information and resources through text message or accessible alternatives.<br>**Assist:** Offer access to a follow-up preconception appointment for personalised assessment and support, including tailored advice, medication review, behavioural support or specialist referral, as appropriate. |

| General principle | Co-PREPARE co-production perspectives | Change needed in primary care (implication for practice) | Co-PREPARE intervention details |
|---|---|---|---|
| | feasible. | intentions, individual priorities and preferences, and clinical and social need. | |
| **Proactive and designed for broad reach** | Participants highlighted the need to raise awareness and reach people who may not recognise a need for care, including underserved groups. Preconception care should not rely on people already knowing about preconception health or independently seeking advice. | **Routine:** Create proactive opportunities to raise awareness of preconception health and available support, using broad opportunities and multiple routes to identify people considering pregnancy and reach people who may otherwise be missed.<br><br>**Provide:** Provide greater intensity of support according to clinical and social need, including those with relevant LTCs or medications. | The very brief intervention is proactively and routinely offered at multiple appropriate contacts.<br><br>The initial opportunity is broad and low-intensity; subsequent intervention is offered according to pregnancy intentions, concerns and clinical or social need. |
| **Supported by routine systems and infrastructure** | Participants highlighted the need for systems to support consistent delivery, including standardised templates and prompts, rather than relying on individual clinicians to remember to raise | **Systems:** Build preconception care into primary care infrastructure. Embed consistent electronic prompts and templates within relevant clinical workflows, alongside standard patient information and clear referral pathways. Record | The proposed very brief intervention includes standardised wording suitable for incorporation into a clinical template for various routine consultations (Supplementary section S5), alongside a standard a text message suitable for delivery via systems such as Accurx, signposting to trusted preconception health information:<br>Patient Info: https://patient.info/pregnancy/planning-to-become-pregnant<br>NHS: https://www.nhs.uk/pregnancy/trying-for-a-baby/ |

| General principle | Co-PREPARE co-production perspectives | Change needed in primary care (implication for practice) | Co-PREPARE intervention details |
| --- | --- | --- | --- |
| | preconception health. | delivery using appropriate clinical coding to enable monitoring of reach and implementation. | Tommy's: https://www.tommys.org/pregnancy-information/planning-a-pregnancy<br><br>A separate preconception care template is available on Ardens and supports more comprehensive follow-up assessment and management. |
| **Embedded and feasible within routine care** | Participants recognised substantial time, workforce and capacity constraints within primary care. Existing contacts such as cervical screening, LARC removal, contraception consultations, LTC reviews and medication reviews were identified as opportunities to introduce preconception health without requiring everyone to attend a separate preconception appointment. | **Integrate brief intervention into existing care:** Use appropriate routine contacts as entry points to a preconception pathway.<br><br>Keep the initial intervention deliberately brief, with information, follow-up or referral where wanted or needed, rather than attempting to deliver comprehensive preconception care within an already time-constrained consultation. | We have given several examples of suggested routine contacts.<br><br>The nurse delivers a very brief intervention during the existing appointment (ask-advise-assist) to initiate the pathway, not provide a comprehensive preconception health check. |
| **Multidisciplinary, with clearly defined responsibilities** | Workshops identified clearly defined primary care roles: nurses to initiate very brief intervention, pharmacists for medication | **Whole team:** Adopt an explicit whole-team pathway. Specify who asks about preconception health, provides initial advice and signposts, books a | Healthcare professional leading the relevant appointment initiates the very brief intervention (prompted by the clinical template), sends further resources by text and can undertake follow-up appointments. Subsequent care is according to need: e.g. pharmacist for medication review, GP for complex clinical or reproductive issues, |

| General principle | Co-PREPARE co-production perspectives | Change needed in primary care (implication for practice) | Co-PREPARE intervention details |
| --- | --- | --- | --- |
| | review, GPs for complex clinical or reproductive issues, reception staff for signposting and booking follow-on appointments. | follow-up appointment, conducts a preconception health appointment, undertakes medication review and manages or escalates complex needs. Link general practice pathways with community pharmacy, sexual health, secondary care reproductive medicine and other services. | health promotion services for relevant behavioural support. Administrative staff may support booking follow-up appointments. |
| **Workforce trained to provide preconception care** | Workshop participants specifically identified a need for standardised training to provide staff with appropriate knowledge and confidence as well as clarity about their remit. | **Capability:** Build preconception care capability across the primary care workforce. Develop standardised, role-appropriate training covering core preconception health knowledge, sensitive discussion of pregnancy intentions, minimum advice (e.g., folic acid), use of the pathway and when or how to refer or escalate. Training requirements should differ according to staff role. | Training development (particularly for nursing staff and healthcare assistants) is beyond the scope of the Co-PREPARE study but recommended as a future priority. |
| **Accessible and equity-oriented** | Participants raised concerns | **Accessibility:** Design for | The very brief intervention reduces reliance on people independently |

| General principle | Co-PREPARE co-production perspectives | Change needed in primary care (implication for practice) | Co-PREPARE intervention details |
| --- | --- | --- | --- |
| | around language barriers, cultural sensitivity, flexible formats or modes of communication, and the risk of widening health inequalities. | equitable reach. Provide multiple accessible formats and routes; translated and culturally appropriate resources; alternatives to digital information provision; monitor whether uptake differs between population groups. | recognising a need for and seeking preconception care. The proposed model includes multiple appropriate routine contacts. Information should be available in accessible formats, and follow-up flexible according to communication and access needs. Reach and uptake should be monitored across population groups. |
| **Connected to wider preventive and community support** | Workshop discussions extended beyond general practice to health-promotion services, community pharmacy, sexual health and broader awareness raising. | **Connected:** Position primary care as a gateway within a wider preconception health system (not the sole provider). Develop clear interfaces with pharmacy, sexual health, behavioural support and health promotion, specialist services and community or public health resources so that primary care can identify need and connect people to appropriate support based on local resources. | The follow-up appointment should identify what support the individual requires and connect them to existing local services, for example smoking cessation, weight/diet support or mental health care. |

### S5: Full template for intervention description and replication (TIDieR) intervention specification (Table S3), proposed scripts and text messages

**Table S3. TIDieR template: Co-PREPARE preconception health very brief intervention in primary care**

| **TIDieR item** | **Co-PREPARE specification** |
| --- | --- |
| **1. Brief name** | Brief intervention on preconception health |
| **2. Why** | To create an opportunity to improve health before pregnancy, in order to improve maternal and infant health |
| **3. Materials** | • Training for nurses (e.g., https://elearning.rcgp.org.uk/mod/page/view.php?id=8662)[1]<br>• Primary care (Ardens) template (wording to embed within existing templates for cervical screening, contraception review, LARC removal, long-term condition review, medication review – see template script)<br>• Template text message signposting to trusted sources:<br><br>*Are you preparing for pregnancy now or at some point in the future? There are things you can do now to support your health and a future baby's health.*<br>*Patient Info: https://patient.info/pregnancy/planning-to-become-pregnant*<br>*NHS: https://www.nhs.uk/pregnancy/trying-for-a-baby/*<br>*Tommy's: https://www.tommys.org/pregnancy-information/planning-a-pregnancy*<br>*Contact the practice if you'd like to follow up with a clinician using this link: [practice to add direct booking link and signpost to local services if available].* |
| **4. Procedures: initial intervention** | • Ask about interest in preconception health: *We know this can be a difficult topic for some people, but we now routinely offer everyone the opportunity to be sent some information about planning or preparing for a future pregnancy. Would you like me to send you some information about this?*<br>• Advise Briefly highlight the importance of preconception health, including folic acid supplementation, and offer to share trusted information and resources through text message or accessible alternatives.<br>• Act through information, brief advice, further preconception appointment available if wanted/needed (patient-initiated).<br>○ Signposting text message as outlined in section 3<br>○ Offer of printed material (Patient Info) if digital access or digital literacy felt to be a barrier<br>○ Highlight translation options on Patient Info or offer of translated printed material if language barrier |
| **4. Procedures: enhanced intervention** | Follow-up appointment with [nurse/GP/pharmacist] to offer tailored preconception assessment/advice; medication/LTC optimisation; |

[1] Specific training materials not discussed in interviews or workshops

| **TIDieR item** | **Co-PREPARE specification** |
| --- | --- |
| | behavioural support; specialist referral where indicated, in accordance with NICE guidelines.<br><br>Assessment uses the existing Ardens preconception health template, covering:<br>• folic acid;<br>• medications/teratogenic risk;<br>• LTCs;<br>• smoking/alcohol;<br>• diet/weight/physical activity;<br>• vaccination/infection;<br>• mental health;<br>• reproductive history/fertility where relevant;<br>• social circumstances/ safeguarding;<br>• partner health/involvement. |
| **5. Who provides** | Whole primary care team, with roles determined by activity and experience<br><br>Brief intervention: nurse or GP<br>Follow-up appointment: nurse (if trained, or specialist referral to:<br>- behavioural health support services<br>- pharmacy for medication review<br>- GP for increased complexity<br>- GP for reproductive history/fertility) |
| **6. How** | Brief intervention entry point primarily face-to-face during routine contact (cervical screening, contraception review, LARC removal, LTC review, medicine review);<br>Subsequent care face-to-face/telephone/digital according to need and preference |
| **7. Where** | GP practice |
| **8. When/how much** | Once during relevant appointment; initial intervention deliberately brief; further appointment according to need |
| **9. Tailoring** | Advice and intensity proportionate to pregnancy intention, clinical/social risk and patient preference. Signposting information provided by text or translated/printed according to need. |
| **10. Modifications** | n/a |
| **11-12 How well (fidelity)** | n/a |

**Text message template (e.g., Accurx or SystmOne):**

Are you preparing for pregnancy now or at some point in the future? There are things you can do now to support your health and a future baby's health.

Patient info: https://patient.info/pregnancy/planning-to-become-pregnant

NHS: https://www.nhs.uk/pregnancy/trying-for-a-baby/

Tommy's: https://www.tommys.org/pregnancy-information/planning-a-pregnancy

Contact the practice if you'd like to follow up with a clinician by using this link: *[practice to add direct booking link or telephone number and signpost to local services if available].*

### S6: Consolidated Criteria for Reporting Qualitative Research (COREQ) checklist

| No. Item | Guide questions/description | Reported on Page # |
| --- | --- | --- |
| **Domain 1: Research team and reflexivity** | | |
| *Personal Characteristics* | | |
| 1. Interviewer/facilitator | Which author/s conducted the interview or focus group? | p.4-5 |
| 2. Credentials | What were the researcher’s credentials? E.g. PhD, MD | p.4-5 |
| 3. Occupation | What was their occupation at the time of the study? | p.4-5 |
| 4. Gender | Was the researcher male or female? | p.4-5 |
| 5. Experience and training | What experience or training did the researcher have? | p.4-5 |
| *Relationship with participants* | | |
| 6. Relationship established | Was a relationship established prior to study commencement? | n/a |
| 7. Participant knowledge of the interviewer | What did the participants know about the researcher? e.g. personal goals, reasons for doing the research | Topic guides Supplementary section S2 |
| 8. Interviewer characteristics | What characteristics were reported about the interviewer/facilitator? e.g. Bias, assumptions, reasons and interests in the research topic | p.4-5 |
| Domain 2: study design | | |
| Theoretical framework | | |
| 9. Methodological orientation and Theory | What methodological orientation was stated to underpin the study? e.g. grounded theory, discourse analysis, ethnography, phenomenology, content analysis | p.4-5 |
| Participant selection | | |
| 10. Sampling | How were participants selected? e.g. purposive, convenience, consecutive, snowball | p.4 and Supplementary section S1 |
| 11. Method of approach | How were participants approached? e.g. face-to-face, telephone, mail, email | p.4 and Supplementary section S1 |
| 12. Sample size | How many participants were in the study? | p.4 and Table 1 |

| | | |
|---|---|---|
| 13. Non-participation | How many people refused to participate or dropped out? Reasons? | n/a |
| Setting | | |
| 14. Setting of data collection | Where was the data collected? e.g. home, clinic, workplace | p.4 |
| 15. Presence of non-participants | Was anyone else present besides the participants and researchers? | Topic guides Supplementary section S2 |
| 16. Description of sample | What are the important characteristics of the sample? e.g. demographic data, date | Table 1 & 2 |
| Data collection | | |
| 17. Interview guide | Were questions, prompts, guides provided by the authors? Was it pilot tested? | Topic guides Supplementary section S2 |
| 18. Repeat interviews | Were repeat interviews carried out? If yes, how many? | n/a |
| 19. Audio/visual recording | Did the research use audio or visual recording to collect the data? | p.4-5 |
| 20. Field notes | Were field notes made during and/or after the interview or focus group? | p.4-5 |
| 21. Duration | What was the duration of the interviews or focus group? | p.4-5 |
| 22. Data saturation | Was data saturation discussed? | n/a |
| 23. Transcripts returned | Were transcripts returned to participants for comment and/or correction? | n/a |
| Domain 3: analysis and findings | | |
| Data analysis | | |
| 24. Number of data coders | How many data coders coded the data? | p.5 |
| 25. Description of the coding tree | Did authors provide a description of the coding tree? | Table 2 and Supplementary section S3 |
| 26. Derivation of themes | Were themes identified in advance or derived from the data? | p.5 |
| 27. Software | What software, if applicable, was used to manage the data? | p.5 |
| 28. Participant checking | Did participants provide feedback on the findings? | p.4-5, Table 1 and Figure 1 |
| Reporting | | |
| 29. Quotations presented | Were participant quotations presented to illustrate the themes/findings? Was each | p.7-13 |

| | | |
|---|---|---|
| | quotation identified? e.g. participant number | |
| 30. Data and findings consistent | Was there consistency between the data presented and the findings? | p.7-15 |
| 31. Clarity of major themes | Were major themes clearly presented in the findings? | p.7-13 |
| 32. Clarity of minor themes | Is there a description of diverse cases or discussion of minor themes? | p.7-13 |
